# Genetic Testing Yield and Post-Transplant Outcomes in a 7-Year Consecutive Cohort of Adult Heart Transplant Recipients

**DOI:** 10.64898/2026.12.07.26369814

**Authors:** Reem Elorbany, Aly Elezaby, Wilson L. Tang, Astrid Torres Zapata, Leena Tran, Erik J. Henricksen, William Hiesinger, Alexander Sandhu, Kiran K. Khush, Tia Moscarello, Victoria Parikh, Karim Sallam

## Abstract

**Background:** Whether genetic background predicts distinct pre- and post-transplant clinical trajectories in heart transplant recipients remains poorly defined. Using a cohort of transplant recipients over 7 consecutive years, we tested whether genetic testing results are associated with pre-transplant clinical characteristics and post-transplant outcomes, and characterized the genetic landscape underlying this population.

**Methods:** We retrospectively studied 505 consecutive heart transplant episodes at Stanford Health Care (2014-2021). Patients were screened for genetic testing eligibility, providing a near-complete cohort-level estimate of genotype prevalence. We compared pre-transplant characteristics and post-transplant outcomes (rejection, infection, mortality at 1 and 3 years) between patients with pathogenic/likely pathogenic (P/LP) variants and those without, using multivariable logistic regression adjusted for demographic factors and comorbidities.

**Results:** Genetic testing was performed in 33% (n=167) of patients, yielding P/LP variants in 50.3% (n=84), most commonly in dilated (69%) and hypertrophic (11.9%) cardiomyopathy. *TTN, LMNA,* and *TNNT2* were most frequently implicated. Patients with P/LP variants showed no significant pre-transplant differences in GDMT-tolerance, ICD therapy, or inotrope dependence, but more often required temporary MCS (adjusted OR 2.43, p=0.001) which may be an era effect. Post-transplant, having a P/LP variant was associated with lower adjusted odds of severe infection (OR 0.32, , 95% CI 0.17–0.62, p<0.01) and lower 3-year mortality (OR 0.26, 95% CI 0.09–0.74, p=0.01).

**Conclusions:** In this consecutive heart transplant cohort, genotype-positive status was associated with greater temporary MCS use but otherwise similar pre-transplant characteristics, and with lower odds of post-transplant severe infection and 3-year mortality. These findings offer reassuring information for counseling genotype-positive heart transplant candidates.

## INTRODUCTION

Heart transplantation remains the gold-standard therapy for selected patients with advanced (stage D) heart failure. Nonischemic dilated cardiomyopathy is the most common diagnosis leading to heart transplantation, and other cardiomyopathies with a potential genetic basis, including hypertrophic, restrictive, and arrhythmogenic cardiomyopathies, comprise a notable minority of transplanted patients.^1^ The contribution of genetic variants to observed cardiomyopathy phenotypes has evolved over the past two decades with a recognition of non-Mendelian inheritance patterns, variable expressivity and incomplete penetrance,, and diverse contribution of acquired factors.^2^

Genotype-based risk stratification and management of genetic cardiomyopathy is evolving. Efforts to improve genotype-based clinical approaches have benefited from studies that define the genetic landscape and outcomes of cardiomyopathy cases.^3^ Whether patients with genetic cardiomyopathies or distinct genotypes have predictable clinical trajectories pre- or post-heart transplant that warrant changes in management is poorly defined. There are several reasons genotype may remain clinically relevant after transplant. The transplant recipient’s pathogenic variant persists in non-cardiac tissues, and some genotypes (e.g., *LMNA*, *DMD*, *LAMP2*, *TTR*, *GLA*) are associated with extracardiac disease, such as skeletal myopathy, conduction disease, or renal failure, that may require continued surveillance and specialty care after transplant. ^3^ Additionally, a genetic diagnosis in a transplant recipient enables cascade screening of at-risk relatives, which can identify family members who would benefit from surveillance or early intervention. ^3^ Understanding whether genotype is associated with post-transplant outcomes may therefore inform both recipient management and family care.

We conducted a single-center study that included regular screening of heart transplant patients for genetic testing eligibility to define the genetic landscape of cardiomyopathies leading to heart transplantation. We also pursued an analysis of pre- and post-heart transplant characteristics and outcomes to identify if genetic testing results are associated with clinical outcomes.

## METHODS

### Overview

This is a retrospective study of adult heart transplant patients examining the proportion of patients with pathogenic or likely pathogenic (P/LP) variants on clinical genetic testing and the relative frequency of genotypes transplanted. The study examines differences in pre-transplant characteristics and post-transplant outcomes stratified by results of genetic testing. This study was approved by the Institutional Review Board of Stanford University (Protocol #66633).

### Population

Adult patients who underwent heart transplantation between 1/1/2014-7/24/2021 at Stanford Healthcare, a tertiary care hospital with a large volume of heart transplantation.

### Data

Clinical data were extracted from the electronic medical record via manual chart review by 4 investigators.

#### Pre-Transplant Clinical Characteristics

Inpatient Transplant: Defined as being hospitalized as an inpatient prior to receiving heart transplant offer.

GDMT Tolerance: Defined as being prescribed the medication within 6 months prior to listing for transplantation irrespective of dose.

ICD therapy: Delivery of appropriate ICD shock or sustained VT within 3 months prior to heart transplantation.

Inotrope-dependent: Continuous use of inotropic support for at least 24 hours prior to heart transplantation.

Temporary mechanical circulatory support (MCS): Use of intra-aortic balloon pump, Impella, TandemHeart, or extracorporeal membrane oxygenation (ECMO) at the time of receiving heart transplantation.

Left Ventricular Assist Device: Durable LVAD implanted at any time prior to heart transplantation.

#### Post-transplant Outcomes

Severe Infection: Documented evidence of infection requiring hospitalization, positive blood culture, or intravenous antibiotics.

CMV: Positive serum CMV viral load or organ-associated CMV infection requiring treatment.

Rejection: Defined as Grade 2R or higher acute cellular rejection or pAMR 1 or higher on endomyocardial biopsy during transplant follow up.

### Genetic Testing

Patients were screened for genetic testing eligibility by a cardiovascular genetic counselor in heart transplant clinic or by heart transplant providers based on clinical suspicion of genetic etiology. Patients with a history of ischemic, valvular, congenital heart disease, or other acquired cardiac condition were not offered genetic testing given limited evidence of a monogenic cause for their heart failure, unless mixed cardiomyopathy was suspected.

A subset of patients underwent genetic testing pre-transplant. The genetic test offered varied due to individual patient characteristics, family history, as well as changes in clinical practice or panel content over time. A positive family history was defined as either one first-degree relative or two second or third-degree relatives identified with a cardiomyopathy, sudden cardiac death, or heart transplantation.

Laboratory-reported variants were reviewed by the cardiovascular genetic counselor at the time of chart review. Variants were classified as not clinically relevant, variants of uncertain significance (VUS) or pathogenic/likely pathogenic (P/LP) per ACMG criteria.^4^ The pre-transplant clinical characteristics, indication for heart transplantation, and post-transplant outcomes were extracted via retrospective chart review and stratified by genetic testing results comparing the P/LP cohort (labeled “genotype-positive”) to a non-tested cohort, a genotype-negative (no clinically relevant variants identified) cohort, and those with VUS. Patients with P/LP variants may have VUS that were deemed not clinically relevant after review of the P/LP variant and the patient’s clinical history.

### Statistical Analysis

Continuous variables were summarized as median and interquartile range and compared between groups using the Wilcoxon rank sum test. Categorical variables were summarized as counts and percentages and compared using Fisher’s exact test. Percentages were calculated among patients with non-missing data unless otherwise specified.

Patients were grouped by genetic testing result. The primary comparison was between patients with a positive genetic testing result and those with negative, variant of uncertain significance, or no genetic testing performed, including not screened, referred, or did not complete testing. Cardiomyopathy type was additionally summarized across three groups: not tested, negative or variant of uncertain significance, and positive genetic testing result.

Pre-transplant clinical factors were compared between genetic testing groups using Fisher’s exact test. Multivariable logistic regression, adjusting for age at transplant, sex, race, diabetes status, and BMI, was used to estimate adjusted odds ratios and 95% confidence intervals for the association between positive genetic testing status and each pre-transplant factor. Because transplant era and mechanical circulatory support practices changed after the 2018 UNOS allocation policy update, sensitivity models were also adjusted for transplantation on or after October 18, 2018.^5^

Post-transplant outcomes included rejection, severe infection, CMV infection, and death at 1 year and 3 years after transplant. Each combination of post-transplant outcome (rejection, severe infection, and death) at each time window (1 year, 3 year) was treated as a separate binary endpoint. Severe infection events were adjudicated by chart review and were counted only if they occurred on or after the transplant date and on or before the administrative censor date. Events occurring after the censor date were retained for audit purposes but were not counted as events in the primary analysis. Patients without an event were censored at the administrative censor date. The administrative censor date was March 31, 2025. Multivariate logistic regression, adjusting for age at transplant, sex, race, diabetes status, and BMI, was used to estimate adjusted odds ratios and 95% confidence intervals for the association between positive genetic testing status and each post-transplant outcome, comparing positive genetic testing status with negative, variant of uncertain significance, or no genetic testing performed.

Kaplan-Meier curves were generated for overall survival and severe-infection-free survival. Follow-up time was censored at 3 years for these analyses. Between-group differences in Kaplan-Meier curves were assessed using the log-rank test. All statistical tests were two-sided, and p-values less than 0.05 were considered statistically significant. Analyses were performed in R studios v4.5.1 (R Foundation for Statistical Computing, Vienna, Austria).

## RESULTS

A total of 504 adult patients underwent 505 heart transplant episodes between 1/14/2014 to 7/24/2021 at Stanford Healthcare, with a median age 57 years, 74.3% (375/505) male, and 46.1% non-white. Among this cohort, 33% (n=167) of patients underwent genetic testing (**Table 1**). Of patients who underwent genetic testing, 50.3% (n=84) were identified as having P/LP variants, 31.1% (n=52) with VUS, and 18.6% (n=31) with no clinically relevant variants (**Figure 1**). Two patients underwent genetic testing, but results were not available for review. An additional 25 patients were screened as eligible for genetic testing and referred but did not complete genetic testing. Also, 80 subjects were not screened for genetic testing because long-term outpatient follow up was at a different center. Results from those patients were adjudicated with the non-tested group. One patient underwent re-transplantation for primary graft dysfunction (PGD) at 6 days post-transplant; this patient was treated as a single subject for statistical analysis.

**Figure 1.**
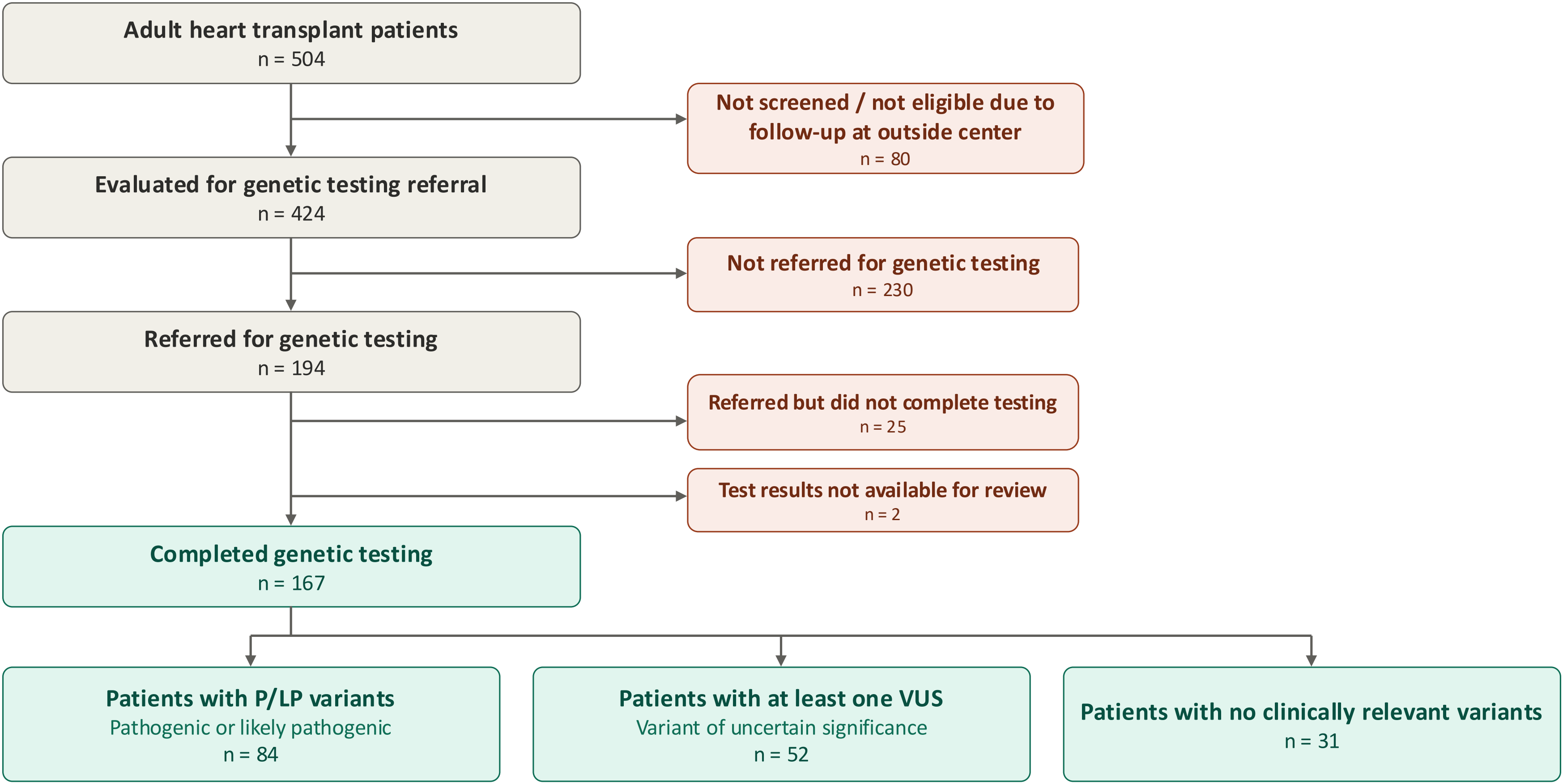
Patient screening, referral, and genetic testing results among adult heart transplant patients. Of 504 adult heart transplant patients transplanted between 1/1/2014 to 7/24/2021 at Stanford Healthcare, 424 were evaluated for genetic testing, 194 were referred for genetic testing, and 167 completed testing, yielding pathogenic/likely pathogenic variants in 84 patients, at least one variant of uncertain significance in 52 patients, and no clinically relevant variants in 31 patients. Patients with P/LP variants may have VUS that were deemed not clinically relevant after review of the P/LP variant and the patient’s clinical history.

**Table 1.**
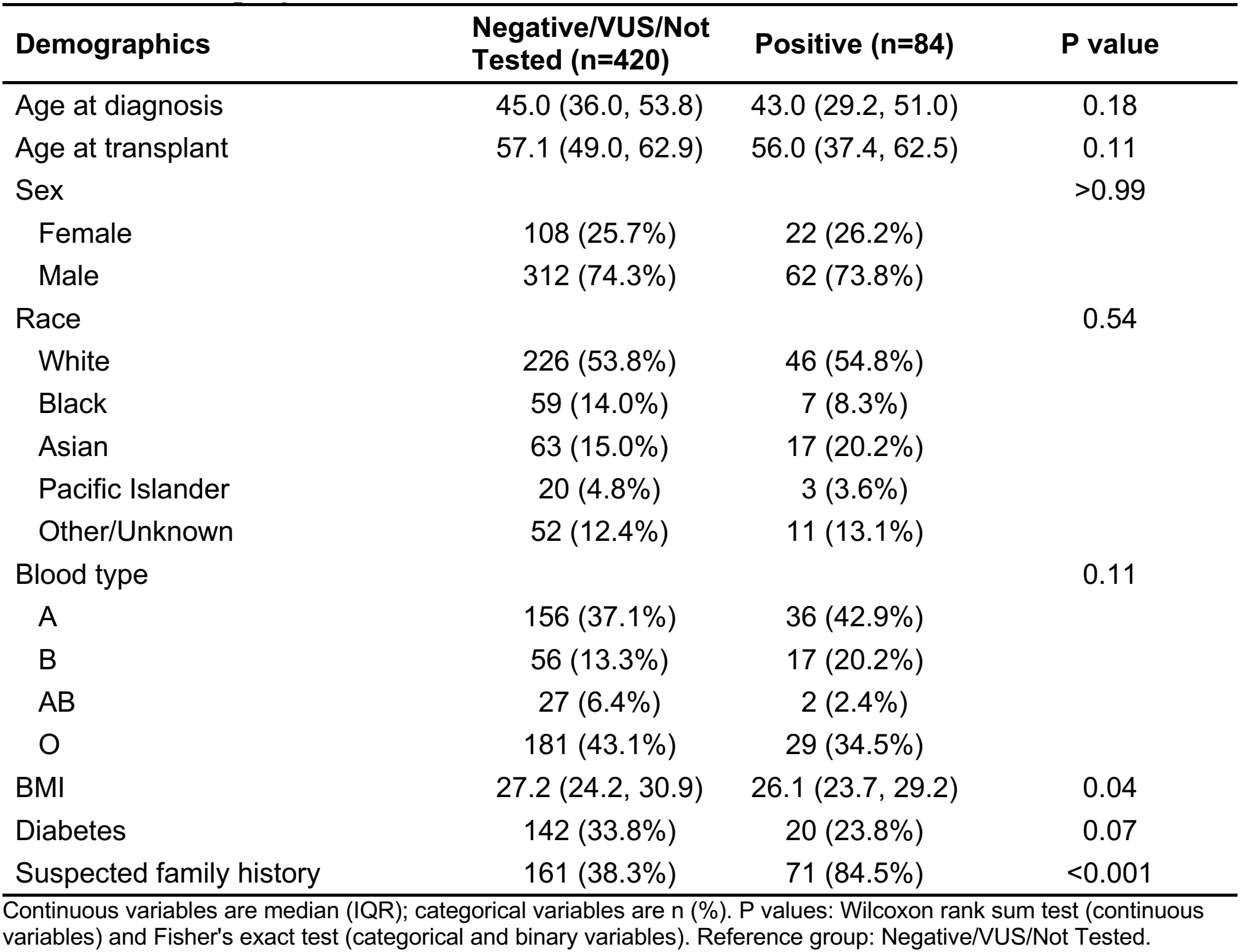
Demographics.

| **Demographics** | **Negative/VUS/Not Tested (n=420)** | **Positive (n=84)** | **P value** |
|---|---|---|---|
| Age at diagnosis | 45.0 (36.0, 53.8) | 43.0 (29.2, 51.0) | 0.18 |
| Age at transplant | 57.1 (49.0, 62.9) | 56.0 (37.4, 62.5) | 0.11 |
| Sex |  |  | >0.99 |
| Female | 108 (25.7%) | 22 (26.2%) |  |
| Male | 312 (74.3%) | 62 (73.8%) |  |
| Race |  |  | 0.54 |
| White | 226 (53.8%) | 46 (54.8%) |  |
| Black | 59 (14.0%) | 7 (8.3%) |  |
| Asian | 63 (15.0%) | 17 (20.2%) |  |
| Pacific Islander | 20 (4.8%) | 3 (3.6%) |  |
| Other/Unknown | 52 (12.4%) | 11 (13.1%) |  |
| Blood type |  |  | 0.11 |
| A | 156 (37.1%) | 36 (42.9%) |  |
| B | 56 (13.3%) | 17 (20.2%) |  |
| AB | 27 (6.4%) | 2 (2.4%) |  |
| O | 181 (43.1%) | 29 (34.5%) |  |
| BMI | 27.2 (24.2, 30.9) | 26.1 (23.7, 29.2) | 0.04 |
| Diabetes | 142 (33.8%) | 20 (23.8%) | 0.07 |
| Suspected family history | 161 (38.3%) | 71 (84.5%) | <0.001 |

Continuous variables are median (IQR); categorical variables are n (%). P values: Wilcoxon rank sum test (continuous variables) and Fisher's exact test (categorical and binary variables). Reference group: Negative/VUS/Not Tested.

**Table 1b.**
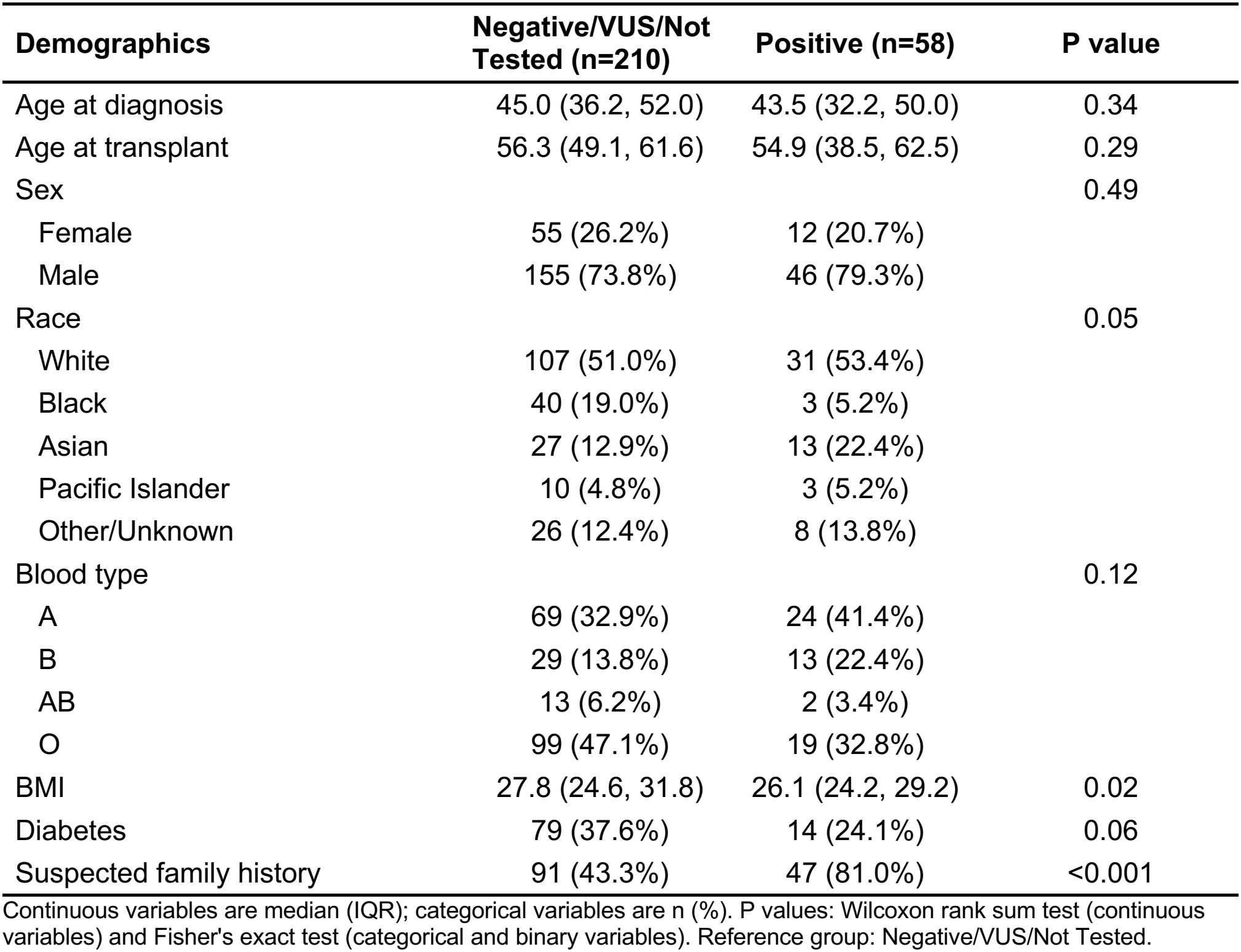
Demographics — DCM Cohort.

| **Demographics** | **Negative/VUS/Not Tested (n=210)** | **Positive (n=58)** | **P value** |
|---|---|---|---|
| Age at diagnosis | 45.0 (36.2, 52.0) | 43.5 (32.2, 50.0) | 0.34 |
| Age at transplant | 56.3 (49.1, 61.6) | 54.9 (38.5, 62.5) | 0.29 |
| Sex |  |  | 0.49 |
| Female | 55 (26.2%) | 12 (20.7%) |  |
| Male | 155 (73.8%) | 46 (79.3%) |  |
| Race |  |  | 0.05 |
| White | 107 (51.0%) | 31 (53.4%) |  |
| Black | 40 (19.0%) | 3 (5.2%) |  |
| Asian | 27 (12.9%) | 13 (22.4%) |  |
| Pacific Islander | 10 (4.8%) | 3 (5.2%) |  |
| Other/Unknown | 26 (12.4%) | 8 (13.8%) |  |
| Blood type |  |  | 0.12 |
| A | 69 (32.9%) | 24 (41.4%) |  |
| B | 29 (13.8%) | 13 (22.4%) |  |
| AB | 13 (6.2%) | 2 (3.4%) |  |
| O | 99 (47.1%) | 19 (32.8%) |  |
| BMI | 27.8 (24.6, 31.8) | 26.1 (24.2, 29.2) | 0.02 |
| Diabetes | 79 (37.6%) | 14 (24.1%) | 0.06 |
| Suspected family history | 91 (43.3%) | 47 (81.0%) | <0.001 |

Continuous variables are median (IQR); categorical variables are n (%). P values: Wilcoxon rank sum test (continuous variables) and Fisher's exact test (categorical and binary variables). Reference group: Negative/VUS/Not Tested.

Of those with identified pathogenic or likely pathogenic variants, a majority were diagnosed with dilated cardiomyopathy (n=58, 69%) or hypertrophic cardiomyopathy (n=10, 11.9%) (**Figure 2**, **Table 2**). Among tested patients with DCM, 50.4% (58/115) had a P/LP variant identified. *TTN* pathogenic variants were the most commonly identified (n=21, 36.2%) followed by *LMNA* (n=14, 24.1%) and *TNNT2* (n=5, 8.6%). Within the HCM cohort, *MYBPC3* (n=6, 60%) and *MYH7* (n=3, 30%) were primarily identified. Within other cardiomyopathies, *TNNT2* (n=3) and *LMNA* (n=2) were most frequently identified, predominantly in patients with restrictive cardiomyopathy. Ischemic cardiomyopathy, valvular cardiomyopathy, or patients with congenital heart disease accounted for 30%, 3.3%, and 9.2% of transplants respectively.

**Figure 2.**
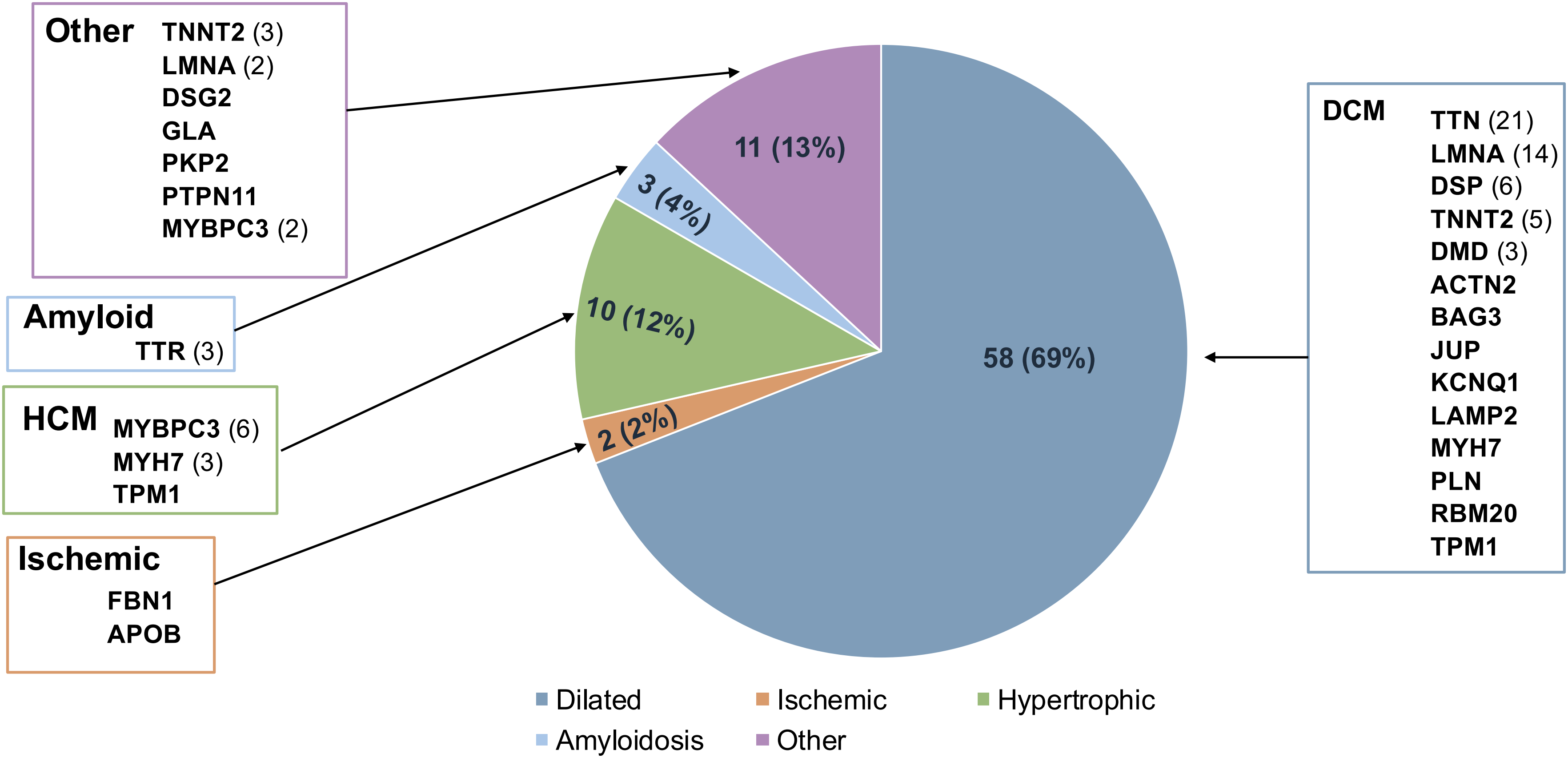
Distribution of cardiomyopathy diagnoses and genetic landscape of positive genetic testing result (n = 84). Pie chart segments represent the proportion of patients with specific cardiomyopathy diagnosis within the genotype-positive patients. Callout boxes list the specific genes in which pathogenic or likely pathogenic variants were identified within each category, with the number of patients carrying a variant in that gene shown in parentheses if more than one patient was affected.

**Table 2.** Cardiomyopathy Type.

| **Cardiomyopathy type** | **Not tested** | **Negative/VUS** | **Positive** |
|---|---|---|---|
| DCM | 153 (45.4%) | 57 (68.7%) | 58 (69.0%) |
| HCM | 7 (2.1%) | 10 (12.0%) | 10 (11.9%) |
| Ischemic | 101 (30.0%) | 4 (4.8%) | 2 (2.4%) |
| Amyloidosis | 10 (3.0%) | 3 (3.6%) | 3 (3.6%) |
| Valvular | 11 (3.3%) | 1 (1.2%) | 0 (0.0%) |
| Congenital | 31 (9.2%) | 2 (2.4%) | 0 (0.0%) |
| Other | 24 (7.1%) | 6 (7.2%) | 11 (13.1%) |

Values are n (% of column). No statistical test was performed.

The most frequently identified genotypes across the entire transplant cohort were *TTN*, *LMNA*, *TNNT2*, *MYBPC3*, and *DSP*. The type of variants observed varied by gene. *TTN* variants were truncating (TTNtv), with 86% located in the A-band and 14% in the Z-disc. *LMNA* variants were evenly split between missense and non-missense variants. *TNNT2* variants were also evenly split between missense and non-missense variants. There was no correlation between variant type (missense vs non-missense) and age at transplant across the cohort or within *TTN* or *LMNA* cohorts.

Demographic characteristics of patients with or without positive genotypes were largely similar with regard to sex, race, and blood type (**Table 1**). Genotype-positive patients trended toward a younger age at the time of transplantation, but this did not reach statistical significance. Genotype-positive patients were more likely to have a suspected family history of cardiac disease (84.5% vs 38.3%, p<0.001) and had a lower BMI (26.1 vs 27.2, p = 0.04).

We next evaluated the pre-transplant clinical characteristics of genotype-positive patients. On univariate analysis, genotype-positive patients showed no significant differences in tolerance of GDMT, ICD therapy or sustained VT within 3 months, or inotrope dependence at the time of transplantation. Patients with positive genotypes were more likely to utilize temporary mechanical circulatory support (MCS) (33.3% vs 16.7%, p<0.001) but had a lower probability of being implanted with a durable LVAD pre-transplant (17.9% vs 30%, p = 0.02) (**Table 3**). In a multivariable model adjusting for age, sex, BMI, race, and diabetes, positive genotype status was associated with higher odds of temporary MCS use (OR 2.43, 95% CI 1.42–4.19, p=0.001) whereas the association with durable LVAD was no longer significant (OR 0.58, 95% CI 0.31–1.08, p = 0.08) (**Table 4**). The association of genotype status with temporary MCS use was no longer significant after sensitivity analysis adjusting for transplantation on or after the 2018 UNOS allocation policy update (OR 1.80, 95% CI 0.97–3.35, p = 0.06), suggesting that this association may be an era effect (**Supplementary Table 1**).

**Table 3.** Univariable Pre-transplant Risk Factors by Genotype-Positive Status.

| **Factor** | **Negative/VUS/<br>Not Tested** | **Positive** | **P value** |
|---|---|---|---|
| Inpatient transplant | 193 (46.0%) | 46 (54.8%) | 0.15 |
| Beta-blocker tolerance | 345 (82.1%) | 66 (78.6%) | 0.44 |
| MRA tolerance | 315 (75.0%) | 65 (77.4%) | 0.68 |
| RAASi tolerance | 339 (80.7%) | 69 (82.1%) | 0.88 |
| ICD firing or sustained VT within 3 months | 53 (12.6%) | 14 (16.7%) | 0.38 |
| Inotrope-dependent | 181 (43.1%) | 39 (46.4%) | 0.63 |
| Temporary MCS pre-transplant | 70 (16.7%) | 28 (33.3%) | <0.001 |
| LVAD pre-transplant | 126 (30.0%) | 15 (17.9%) | 0.02 |

Values are n (%). P values: Fisher's exact test.

**Table 4.** Multivariable Pre-transplant Risk Factors by Genotype-Positive Status.

| **Factor** | **N** | **Events** | **Odds Ratio** | **95% CI** | **P value** |
|---|---|---|---|---|---|
| Inpatient transplant | 504 | 239 | 1.22 | 0.75–1.98 | 0.43 |
| Beta-blocker tolerance | 504 | 411 | 0.92 | 0.51–1.67 | 0.79 |
| MRA tolerance | 504 | 380 | 1.18 | 0.67–2.09 | 0.56 |
| RAASi tolerance | 504 | 408 | 1.32 | 0.71–2.47 | 0.38 |
| ICD firing or sustained VT within 3 months | 504 | 67 | 1.27 | 0.66–2.44 | 0.48 |
| Inotrope-dependent | 504 | 220 | 1.06 | 0.65–1.71 | 0.82 |
| Temporary MCS pre-transplant | 504 | 98 | 2.43 | 1.42–4.19 | 0.001 |
| LVAD pre-transplant | 504 | 141 | 0.58 | 0.31–1.08 | 0.08 |

Odds ratios (Positive vs Negative/VUS/Not Tested) are from logistic regression adjusted for age at transplant, sex, race (White vs other), diabetes, and BMI. 95% CIs are Wald intervals.

With regard to post-transplant outcomes, genotype-positive patients were less likely to experience severe infections at 1 year and 3 years on univariable analysis compared to all other patients (11.9% vs 30% and 14.3% vs 34.3% respectively, p < 0.001) (**Table 5**). Genotype-positive patients also had a lower observed mortality at 3 years (4.8% vs 16.4%, p=0.004). After adjusting for age, sex, race, diabetes, and BMI, patients with positive genotype had a lower odds of severe infection at 1 year and 3 years (OR 0.32, 95% CI 0.17–0.62, p <0.01) and death at 3 years (OR 0.26, 95% CI 0.09–0.74, p=0.01) (**Table 6**). In time-to-event analysis, Kaplan-Meier curves show significantly higher overall survival (log-rank p=0.0076) and severe-infection-free survival (log-rank p<0.001) in heart transplant recipients with positive genetic test result at 3 years post-transplant compared to negative genotype/ VUS/ untested patients (**Figure 3).** There were no significant differences in rejection or CMV infection.

**Figure 3.**
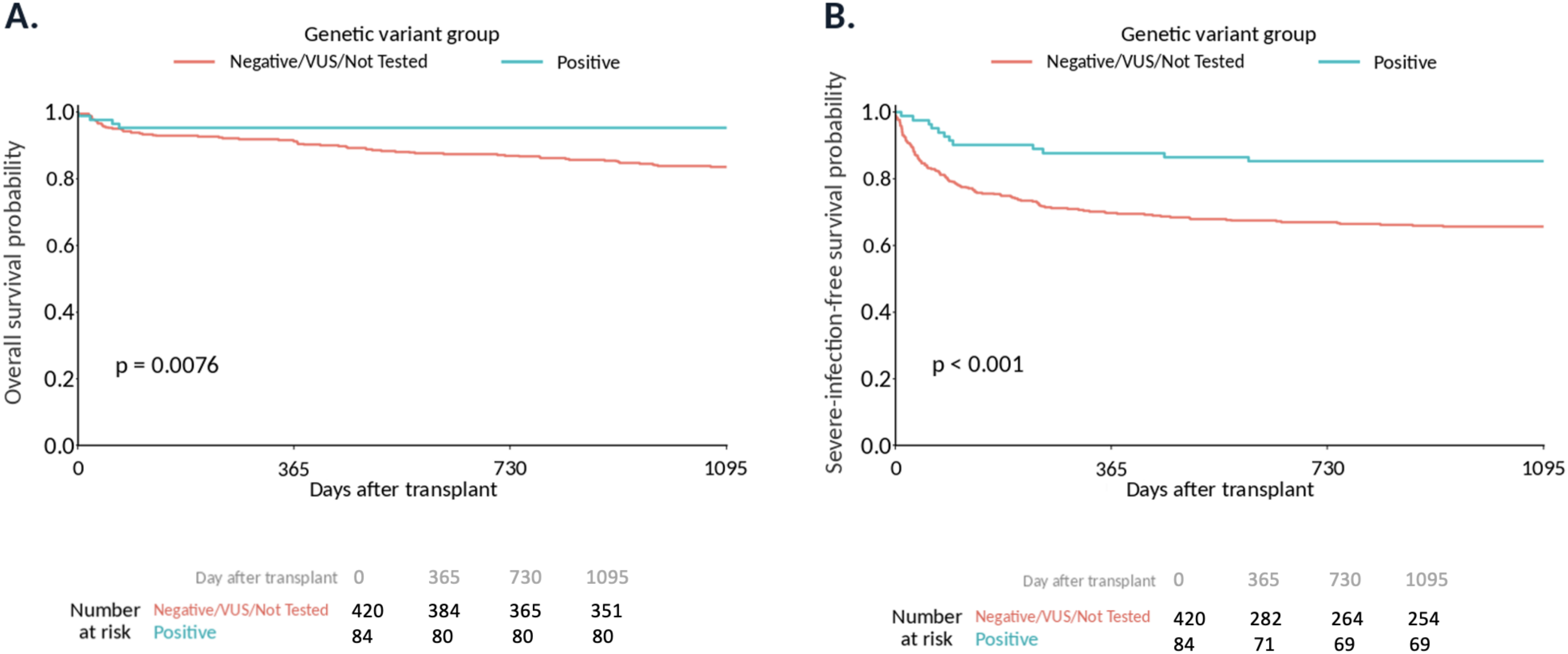
Kaplan-Meier survival curves stratified by genetic testing result. (A) Survival among heart transplant recipients and (B) severe-infection-free survival among heart transplant recipients. Comparison of patients with a positive genetic testing result (Positive) to those with a negative, variant of uncertain significance, or no genetic testing performed (Negative/VUS/Not Tested). Follow-up was censored at 3 years (1095 days) post-transplant. Between-group differences were assessed using the log-rank test. Overall survival was significantly higher in the Positive group (p = 0.0076); severe-infection-free survival was also significantly higher in the Positive group (p < 0.001).

**Table 5.** Univariable Post-transplant Outcomes by Genotype-Positive Status.

| **Factor** | **Negative/VUS/<br>Not Tested** | **Positive** | **P value** |
|---|---|---|---|
| Rejection within 1 year | 76 (18.1%) | 19 (22.6%) | 0.36 |
| Rejection within 3 years | 101 (24.0%) | 19 (22.6%) | 0.89 |
| Severe infection within 1 year | 126 (30.0%) | 10 (11.9%) | <0.001 |
| Severe infection within 3 years | 144 (34.3%) | 12 (14.3%) | <0.001 |
| Death within 1 year | 37 (8.8%) | 4 (4.8%) | 0.28 |
| Death within 3 years | 69 (16.4%) | 4 (4.8%) | 0.004 |
| CMV infection | 110 (26.2%) | 22 (26.2%) | >0.99 |

Values are n (%). P values: Fisher's exact test. CMV infection = any CMV infection.

**Table 6.**
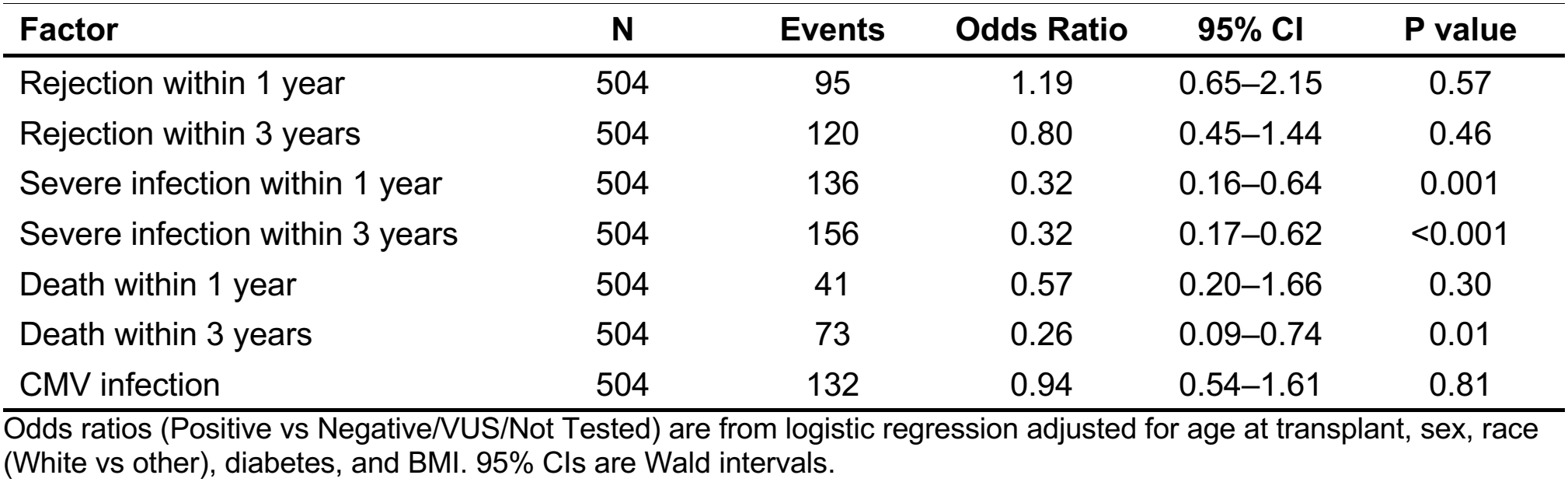
Multivariable Post-transplant Outcomes by Genotype-Positive Status.

We then performed a sub-cohort analysis on patients with DCM, aiming to exclude patients with other known causes of cardiomyopathy (e.g. ischemic, congenital) and enrich for patients who would have otherwise qualified for genetic testing. On univariate analysis, genotype-positive DCM patients showed no difference in tolerance of GDMT, ICD therapy, or need for temporary MCS pre-transplant, compared to genotype-negative, VUS, or untested DCM patients. Genotype-positive DCM patients had lower probability of durable LVAD implantation on univariate analysis (19% vs 38.6%, p=0.005), and this association persisted after adjusting for clinical characteristics (OR 0.41, 95% CI 0.19–0.88, p=0.02) (**Table 7a-7b**). Genotype-positive DCM patients were less likely, after adjustment for clinical characteristics, to have post-transplant severe infection at 1 or 3 years compared with the reference group (OR 0.28, 95% CI 0.11–0.76, and OR 0.34, 95% CI 0.14–0.82, respectively). In contrast, the association with 3-year mortality was not significant in the DCM sub-cohort (5.2% vs 13.3%; OR 0.37, 95% CI 0.10–1.28, p=0.12) (**Table 8a-8b**).

**Table 7a.** Univariable DCM Cohort Pre-transplant Factors.

| **Factor** | **Negative/VUS/ Not Tested** | **Positive** | **P value** |
|---|---|---|---|
| Inpatient transplant | 100 (47.6%) | 34 (58.6%) | 0.18 |
| Beta-blocker tolerance | 179 (85.2%) | 46 (79.3%) | 0.31 |
| MRA tolerance | 169 (80.5%) | 44 (75.9%) | 0.46 |
| RAASi tolerance | 179 (85.2%) | 50 (86.2%) | >0.99 |
| ICD firing or sustained VT within 3 months | 20 (9.5%) | 10 (17.2%) | 0.10 |
| Inotrope-dependent | 95 (45.2%) | 27 (46.6%) | 0.88 |
| Temporary MCS pre-transplant | 52 (24.8%) | 22 (37.9%) | 0.07 |
| LVAD pre-transplant | 81 (38.6%) | 11 (19.0%) | 0.005 |

Values are n (%). P values: Fisher's exact test.

**Table 7b.** DCM Cohort: Multivariable Pre-transplant Factors by Genotype-Positive Status.

| **Factor** | **N** | **Events** | **Odds Ratio** | **95% CI** | **P value** |
|---|---|---|---|---|---|
| Inpatient transplant | 268 | 134 | 1.22 | 0.66–2.27 | 0.52 |
| Beta-blocker tolerance | 268 | 225 | 0.78 | 0.35–1.71 | 0.53 |
| MRA tolerance | 268 | 213 | 0.83 | 0.41–1.70 | 0.61 |
| RAASi tolerance | 268 | 229 | 1.35 | 0.56–3.25 | 0.50 |
| ICD firing or sustained VT within 3 months | 268 | 30 | 1.66 | 0.71–3.88 | 0.25 |
| Inotrope-dependent | 268 | 122 | 0.82 | 0.44–1.53 | 0.54 |
| Temporary MCS pre-transplant | 268 | 74 | 1.73 | 0.90–3.33 | 0.10 |
| LVAD pre-transplant | 268 | 92 | 0.41 | 0.19–0.88 | 0.02 |

Odds ratios (Positive vs Negative/VUS/Not Tested) are from logistic regression adjusted for age at transplant, sex, race (White vs other), diabetes, and BMI. 95% CIs are Wald intervals.

**Table 8a.**
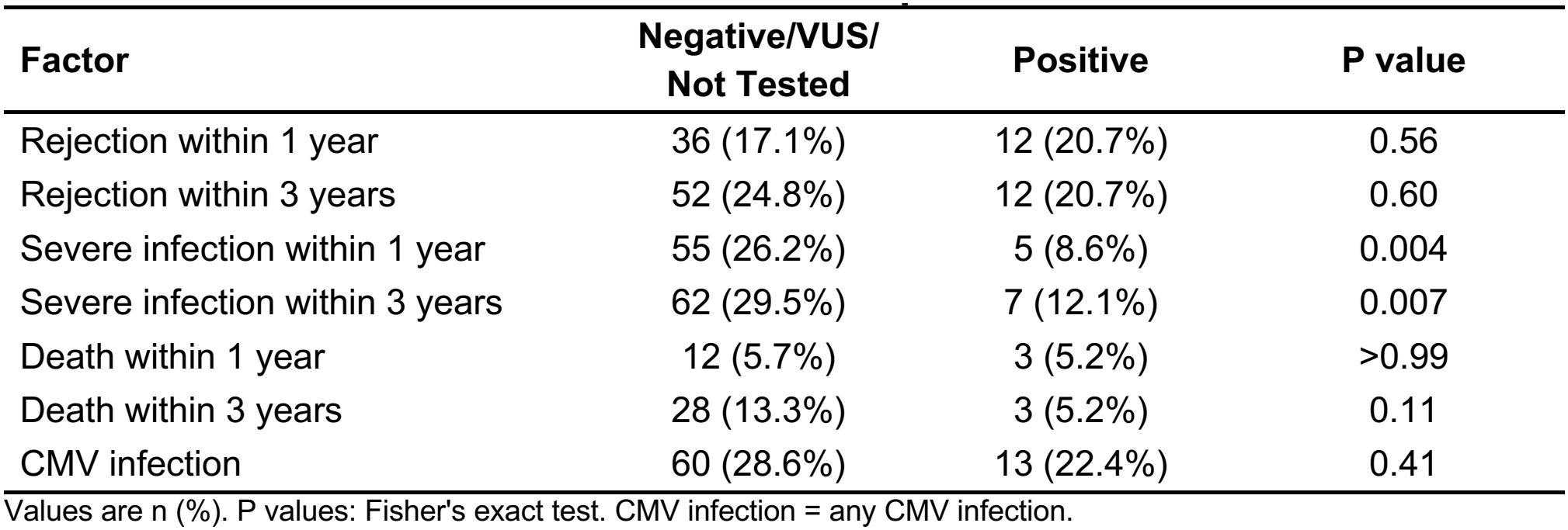
Univariable DCM Cohort Post-transplant Outcomes.

| **Factor** | **Negative/VUS/ Not Tested** | **Positive** | **P value** |
|---|---|---|---|
| Rejection within 1 year | 36 (17.1%) | 12 (20.7%) | 0.56 |
| Rejection within 3 years | 52 (24.8%) | 12 (20.7%) | 0.60 |
| Severe infection within 1 year | 55 (26.2%) | 5 (8.6%) | 0.004 |
| Severe infection within 3 years | 62 (29.5%) | 7 (12.1%) | 0.007 |
| Death within 1 year | 12 (5.7%) | 3 (5.2%) | >0.99 |
| Death within 3 years | 28 (13.3%) | 3 (5.2%) | 0.11 |
| CMV infection | 60 (28.6%) | 13 (22.4%) | 0.41 |

Values are n (%). P values: Fisher's exact test. CMV infection = any CMV infection.

**Table 8b.** DCM Cohort: Multivariable Post-transplant Outcomes by Genotype-Positive Status.

| **Factor** | **N** | **Events** | **Odds Ratio** | **95% CI** | **P value** |
|---|---|---|---|---|---|
| Rejection within 1 year | 268 | 48 | 1.12 | 0.51–2.42 | 0.78 |
| Rejection within 3 years | 268 | 64 | 0.69 | 0.32–1.47 | 0.34 |
| Severe infection within 1 year | 268 | 60 | 0.28 | 0.11–0.76 | 0.01 |
| Severe infection within 3 years | 268 | 69 | 0.34 | 0.14–0.82 | 0.02 |
| Death within 1 year | 268 | 15 | 1.01 | 0.27–3.88 | 0.98 |
| Death within 3 years | 268 | 31 | 0.37 | 0.10–1.28 | 0.12 |
| CMV infection | 268 | 73 | 0.64 | 0.31–1.31 | 0.22 |

Odds ratios (Positive vs Negative/VUS/Not Tested) are from logistic regression adjusted for age at transplant, sex, race (White vs other), diabetes, and BMI. 95% CIs are Wald intervals.

## DISCUSSION

This study examined the genetic testing results in a systematically screened cohort of 505 consecutive heart transplant episodes at a high-volume academic center. We found that approximately one third of the patient cohort underwent genetic testing, with approximately half of the genetic tests yielding P/LP variants. The diagnostic categories most associated with pathogenic variants were dilated cardiomyopathy and hypertrophic cardiomyopathy. Genotype-positive patients did not show major differences in pre-transplant comorbidities outside of BMI. Genotype-positive patients were more likely to require temporary MCS and, within the DCM sub-cohort, less likely to have been bridged with a durable LVAD. In addition, genotype-positive patients were less likely to have severe infections and had a lower post-transplant 1- and 3-year mortality rate compared to all other patients.

A number of studies have examined the yield of genetic testing in patients with advanced heart failure or heart transplantation.^6–13^ Our data reinforce this body of literature with a large contemporary cohort of patients undergoing heart transplantation and provide additional insight into pre- and post-transplant clinical trajectories. The yield of P/LP variants on genetic testing in prior studies ranged from 23 to 53%.^14^ The variability likely reflects institutional differences in patterns of referral for genetic testing and variability in identifying a proband as being possibly familial. To our knowledge, this is among the largest single-center cohorts of consecutive heart transplant recipients, and those that continued care at the center were screened in heart transplant clinic by a genetic counselor or clinical treatment team to determine eligibility for genetic testing. This approach provides a less biased cross-sectional examination of the genetic landscape of heart transplant recipients and associated outcomes.

Our yield of P/LP findings on clinical genetic testing is at the higher end of the genetic testing P/LP yield range reported by similar sized studies. This likely reflects the strength of having systematic evaluation of cases by a cardiovascular genetic counselor and advances in systematic curation and re-evaluation of identified variants done at our center. The high yield of clinical genetic testing speaks to potential gains from routine consideration of genetic testing in heart transplant patients and the opportunity for cascade screening of family members of heart transplant recipients.

In the tested population, the yield of clinical genetic testing for dilated cardiomyopathy was 50%, considerably higher than genetic testing yield reported for DCM in general. ^2,15^ This is consistent with studies suggesting that genotype-positive DCM carries a worse prognosis than genotype-negative DCM.^4,5^ Hypertrophic cardiomyopathy P/LP genetic testing yield in our cohort was 50%, also higher than the yield of clinical genetic testing in the broader HCM population.^16–18^ Of note HCM accounted for 5% of all heart transplants performed over that period despite similar or higher population prevalence compared to DCM, speaking to the relatively favorable long-term prognosis of the disorder.^17^

The specific genes in which P/LP variants were identified in our heart transplant cohort were largely similar to published studies on DCM: *TTN* remains the most common genetic cause of DCM, and was identified in a similar proportion of transplant patients compared to heart failure cohorts. *LMNA* represented 24% of genotype-positive transplanted DCM cases and two cases that presented as restrictive cardiomyopathy. The relative overrepresentation of *LMNA* is in line with other studies that suggested a higher risk of end stage heart failure associated with the genotype.^6,12,19^ We did not identify a meaningful correlation between variant type and heart transplantation although our study was underpowered to detect such differences.

The pre-transplant clinical presentations of genotype-positive cases were largely similar to the remainder of the cohort with respect to tolerance of GDMT, ICD therapy, and inotrope dependence at the time of transplant. Thus, in our study we did not identify subacute clinical differences in genotype-positive patients that would motivate differential risk stratification or management approach for those patients. It is important to note that we examined these endpoints 6 months prior to transplant, and the possibility of earlier variation in clinical trajectories is possible. Genotype-positive patients had higher temporary MCS use and, among those with DCM, lower durable LVAD use, despite adjustment for age and comorbidities. Transplant era likely contributes to this finding, as the 2018 allocation policy change prioritized those requiring temporary MCS to treat cardiogenic shock. Additionally, this finding may have been in part driven by hypertrophic and restrictive cardiomyopathy cases not being eligible for durable MCS, concerns about genetic causes being associated with greater risk of RV dysfunction with durable MCS, or that clinicians were biased towards heart transplantation as an initial treatment strategy in younger patients with lower burden of comorbidities.

Genotype-positive recipients had more favorable post-transplant outcomes than the reference group of all patients without positive genetic testing. On multivariable analysis, the association persisted for the risk of severe infection and death at 3 years after adjusting for age, sex, race, diabetes, and BMI. Nonetheless, these associations may reflect residual confounding by a lower burden of unrecognized clinical factors. Although baseline characteristics did not differ statistically, there was a consistent trend for genotype-positive recipients having lower burden of risk factors and comorbidities, which may have influenced our findings. Overall, our data are reassuring that genotype-positive recipients have at least similar, if not better, short- to intermediate-term post-transplant survival compared with other heart transplant recipients. This information may be valuable when counseling transplant candidates and recipients about genetic testing, and supports cascade screening of at-risk relatives.

There are several limitations to our study. First, this was a single-center study subject to institutional practice biases and more uniform approaches to care. Approximately 16% of the cohort (80/504) was never screened for genetic testing eligibility because long-term follow-up occurred at another center. This is reflective of the broad geographic referral patterns at high volume tertiary heart transplant centers with a proportion of patients receiving limited pre- or post-transplant outpatient care. In addition, 5% of patients did not complete genetic testing despite referrals being placed, possibly reflecting personal or financial limitations in pursuing genetic testing. Nonetheless, the referral and attrition rates are similar to or better than those in prior studies.^7^ Incomplete testing may have affected our outcome comparisons, as some untested patients in the reference group likely carry P/LP variants, and *TTN* pathogenic variants were not included on genetic testing panels prior to 2015. This implies that P/LP findings may be present in an even larger proportion of heart transplant recipients than in our study. In addition, variability in charted documentation of family history, diagnosis, clinical events and outcomes may have impacted our findings. Also, our sample size does not permit gene-specific examination of pre- or post-transplant outcomes. Finally, variant re-adjudication, while periodically completed at our center, may alter classifications of variants of uncertain significance over time, affecting the overall proportion of P/LP results in this cohort. Additionally, the reference group was heterogeneous with respect to underlying diagnosis, and the number of deaths among genotype-positive recipients was small.

## CONCLUSION

Our study found that at least 1 in 6 (16.7%) heart transplant patients had pathogenic or likely pathogenic variants identified on clinical genetic testing. Genotype-positive patients did not exhibit major differences in pre-transplant clinical trajectories and their post-transplant outcomes were similar to or better than the remainder of heart transplant recipients. Taken together, these findings support broader consideration of genetic testing in heart transplant patients and provide a reassuring signal when counseling those patients on clinical outcomes associated with a positive genetic testing result. Additional studies are needed to validate these observations in multi-institution cohorts and examine genotype-specific pre- and post-transplant outcomes.

## Data Availability

All data produced in the present study are available upon reasonable request to the authors.

---

**Supplementary Table 1.**
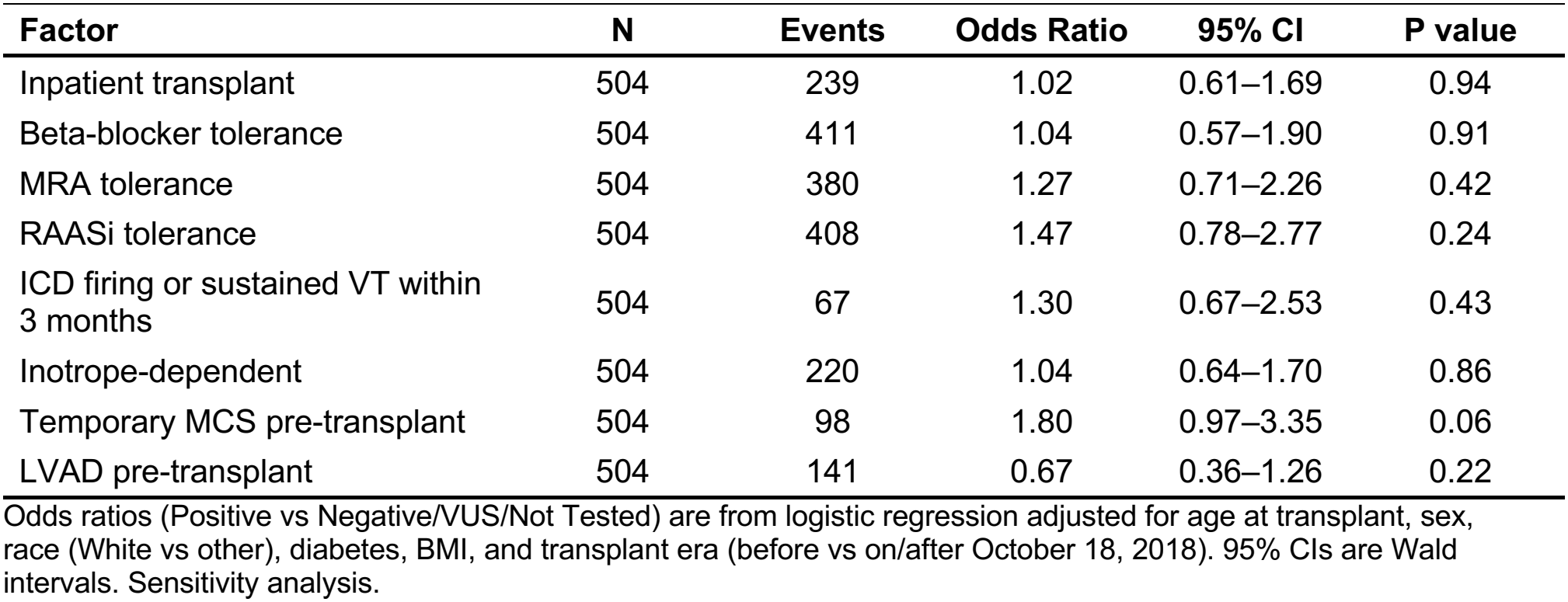
Multivariable Pre-transplant Risk Factors by Genotype-Positive Status, Adjusted for Transplant Era.

**Supplementary Table 2.** Multivariable Post-transplant Outcomes by Genotype-Positive Status, Adjusted for Transplant Era.

| **Factor** | **N** | **Events** | **Odds Ratio** | **95% CI** | **P value** |
|---|---|---|---|---|---|
| Rejection within 1 year | 504 | 95 | 1.27 | 0.69–2.31 | 0.44 |
| Rejection within 3 years | 504 | 120 | 0.87 | 0.48–1.58 | 0.65 |
| Severe infection within 1 year | 504 | 136 | 0.34 | 0.17–0.70 | 0.003 |
| Severe infection within 3 years | 504 | 156 | 0.35 | 0.18–0.68 | 0.002 |
| Death within 1 year | 504 | 41 | 0.60 | 0.20–1.78 | 0.36 |
| Death within 3 years | 504 | 73 | 0.27 | 0.09–0.77 | 0.01 |
| CMV infection | 504 | 132 | 0.83 | 0.47–1.44 | 0.50 |

Odds ratios (Positive vs Negative/VUS/Not Tested) are from logistic regression adjusted for age at transplant, sex, race (White vs other), diabetes, BMI, and transplant era (before vs on/after October 18, 2018). 95% CIs are Wald intervals. Sensitivity analysis.

**Supplementary Table 3.** Pathogenic/Likely Pathogenic Variants Identified.

| **Gene** | **Protein change** | **Nucleotide change** | **Variant type** |
|---|---|---|---|
| ACTN2 | p.Gln860Stop | c.2578C>T | Nonsense |
| APOB | p.Arg3527Gln | c.10580G>A | Missense |
| BAG3 | p.Gly25Aspfs*186 | c.72del | Frameshift |
| DMD | p.Arg1844* | c.5530C>T | Nonsense |
| DMD | — | deletion from exons 45-47 | Deletion |
| DMD | — | Deletion (Exons 45-51) | Deletion |
| DSG2 | p.Arg46Gln | c.137G>A | Missense |
| DSP | — | c.939+1G>A | Splice site |
| DSP | — | c.939+1G>T | Splice site |
| DSP | p.Gln175X | c.523C>T | Nonsense |
| DSP | p.Arg941* | c.2821C>T | Nonsense |
| DSP | p.Gln1446Hisfs*6 | c.4337_4338insTGCT | Frameshift |
| DSP | p.Thr983Hisfs*22 | c.2947_2948delAC | Frameshift |
| FBN1 | p.Met356Ilefs*6 | c.1067dupT | Frameshift |
| GLA | — | c.999+2T>C | Splice site |
| KCNQ1 | p.Gln244* | c.730C>T | Nonsense |
| LAMP2 | p.Val310Ile | c.928G>A | Missense |
| LMNA | 5' exon 1 deletion | — | Deletion |
| LMNA | — | c.513+2T>G | Splice site |
| LMNA | p.Leu323GlyfsX7 | c.967_968delCT | Frameshift |
| LMNA | p.Arg541His | c.1622G>A | Missense |
| LMNA | p.Arg377Cys | c.1129C>T | Missense |
| LMNA | — | c.640-10A>G | Splice site |
| LMNA | p.Arg216Cys | c.646C>T | Missense |
| LMNA | p.Lys117Glufs | c.348dupG | Frameshift |
| LMNA | — | c.513+2T>G | Splice site |
| LMNA | p.Arg377Cys | c.1129C>T | Missense |
| LMNA | p.Arg190Trp | c.568C>T | Missense |
| LMNA | — | c.640-10A>G | Splice site |
| LMNA | p.Gln246* | — | Nonsense |
| LMNA | p.Arg216Cys | c.646C>T | Missense |
| LMNA | p.Arg166Pro | c.497G>C | Missense |
| MYBPC3 | — | IVS11-9G>A | Splice site |
| MYBPC3 | p.Pro161Hisfs*6 | c.480delG | Frameshift |
| MYBPC3 | — | c.3330+5G>C (aka IVS30+5 G>C) | Splice site |
| MYBPC3 | p.Asp770Asn | c.2308G>A | Missense |
| MYBPC3 | — | c.1928-2A>G | Splice site |
| MYBPC3 | p.Ala364Thr | c.1090G>A | Missense |
| MYBPC3 | p.Trp792Arg | c.2374T>C | Missense |
| MYBPC3 | p.Lys505del | c.1513_1515del | Deletion |
| MYH7 | p.Gly716Arg | c.2146G>A | Missense |
| MYH7 | p.Arg719Gln | c.2156G>A | Missense |
| MYH7 | p.Gln222His | c.666G>C | Missense† |
| MYH7 | p.Arg453Cys | c.1357C>T | Missense |
| PKP2 | — | c.224-3C>G | Splice site |
| PLN | p.Arg9Cys | c.25C>T | Missense |
| PTPN11 | p.Gly503Arg | c.1507G>A | Missense |
| RBM20 | p.Arg634Gln | c.1901G>A | Missense |
| TNNT2 | — | IVS15+1G>A | Splice site‡ |
| TNNT2 | p.Lys210del | c.629_631delAGA | Deletion |
| TNNT2 | p.Arg92Trp | c.274C>T | Missense |
| TNNT2 | p.Arg92Trp | c.274C>T | Missense |
| TNNT2 | p.Lys210del | c.629_631del | Deletion |
| TNNT2 | p.Lys210del | c.629_631del | Deletion |
| TNNT2 | p.Gly92Glu | c.275G>A | Missense |
| TNNT2 | p.Gly92Glu | c.275G>A | Missense |
| TPM1 | p.Glu192Lys | c.574G>A | Missense |
| TPM1 | p.Glu192Lys | c.574G>A | Missense |
| TTN | p.His17355Argfs*17 | c.52063_52064insAlu | Nonsense |
| TTN | p.Arg17616* | c.52846C>T | Nonsense |
| TTN | p.Glu14723ArgfsX28 | c.44166delA | Frameshift |
| TTN | p.K651* | c.1951A>T | Nonsense |
| TTN | — | c.59072_59073delTT | Frameshift |
| TTN | p.Trp23186X | c.69558G>A | Nonsense |
| TTN | p.Ala24442Profs*4 | c.73324_73328delinsC | Nonsense |
| TTN | p.Val4291fs | c.12870dup | Frameshift |
| TTN | p.Arg14072Ter | c.42214C>T | Nonsense |
| TTN | p.Tyr24786* | c.74358del | Nonsense |
| TTN | p.Leu27334Argfs*9 | c.82001_82002del | Frameshift |
| TTN | p.Asp26710Leufs*11 | c.80125_80126dup | Frameshift |
| TTN | p.Ala25483Tyrfs*2 | c.76446_76447del | Frameshift |
| TTN | p.Trp28963Cysfs*2 | c.86889del | Frameshift |
| TTN | p.Gln14534Ter | c.43600C>T | Nonsense |
| TTN | p.Arg25552Ter | c.76654C>T | Nonsense |
| TTN | p.Val19187fs | c.57558del | Frameshift |
| TTN | — | c.49648+2del | Splice donor |
| TTN | p.Leu21451* | c.64352T>A | Nonsense |
| TTN | p.Glu26126delinsAlaLeuTer | c.78369_78376dup | Nonsense* |
| TTN | p.Val1289Leufs*108 | c.3864del | Frameshift |
| TTN | p.Leu1939Serfs*2 | c.5814_5815insT | Frameshift |
| TTR | p.Val122Ile | — | Missense‡ |
| TTR | p.Val122Ile | — | Missense |
| TTR | p.Val122Ile | — | Missense |

